# Proteomic Signatures of Diet Reflect Cardiovascular Risk in CARDIA and MESA

**DOI:** 10.64898/2026.12.09.26370098

**Authors:** Aditya Sarkar, David R. Jacobs, Michael Mi, Jerome I. Rotter, James G. Terry, John Jeffrey Carr, Ravi Kalhan, Gabrielle Liu, Bina Y. Choi, Laura A. Colangelo, Peter Durda, Kent D. Taylor, Craig Johnson, Robert E. Gerszten, Usman A. Tahir, Mark O. Goodarzi, Andrew S. Perry, Alexis C. Wood

**Affiliations:** Vanderbilt University, Nashville, TN, United States; University of Minnesota, Minneapolis, MN, United States; Beth Israel Deaconess Medical Center, Boston, MA, United States; The Lundquist Institute, Torrance, CA, United States; Vanderbilt Translational and Clinical Cardiovascular Research Center, Nashville, TN, United States; Feinberg School of Medicine, Northwestern University, Chicago, IL, United States; UC Davis Health, Sacramento, CA, United States; Brigham and Women’s Hospital, Harvard University, Boston, MA, United States; Larner College of Medicine, University of Vermont, Colchester, VT, United States; University of Washington, Seattle, WA, United States; Cedars-Sinai Medical Center, Los Angeles, CA, United States; USDA ARS Children’s Nutrition Research Center, Baylor College of Medicine, Houston, TX, United States

**Keywords:** diet, cardiovascular disease, proteomics

## Abstract

Dietary patterns influence cardiovascular disease (CVD) risk through complex molecular pathways that are not fully understood. To elucidate these pathways, we analyzed circulating proteomic profiles in 2,347 participants from CARDIA. Dietary intake was assessed via detailed questionnaires, and proteomic quantification was performed using SomaScan 7k platform. We identified thousands of proteins associated with specific food groups and dietary patterns and developed multi-protein panels reflective of diet quality. These proteomic scores correlated with traditional CVD risk factors (e.g., lipids, blood pressure, visceral fat) and subclinical disease measures (e.g., coronary artery calcium, left ventricular global longitudinal strain). We tested the association of the dietary proteomic scores with death and incident CVD in CARDIA (N=2,347) and in 5,201 MESA (N=5,201; required recalibration of scores to Olink Explore 3072 platform). Higher proteomic scores for healthy dietary patterns (APDQS, and plant consumption) were associated with reduced risk of incident CVD and all-cause mortality, while scores reflecting higher meat consumption predicted increased risk; limited numbers of events in CARDIA led to inconsistent results in that cohort. These results indicate that proteomic signatures are associated with diet-related biological processes linked to CVD risk and may offer potential for improved molecular phenotyping and risk assessment beyond conventional dietary assessments.

## INTRODUCTION

Cardiovascular disease (CVD) is the leading cause of death in the United States and is strongly influenced by health behaviors such as diet^1–3^. Epidemiological evidence linking dietary habits to CVD emerged in the 1950s, initially focusing on fat consumption^4^. Over time research has evolved to link a wide range of dietary exposures to CVD including sugar^5^, trans fat^6^, and red meat^7^, among a host of others. Underscoring the clinical importance of diet in both primary and secondary CVD prevention, several randomized clinical trials have demonstrated that dietary interventions reduce CVD risk, even among those with established disease^8–10^. However, despite these well-established effects at the population level, implementing and monitoring dietary prescriptions in clinical practice remains challenging^11^. Advances in high-throughput proteomics platforms have enabled the simultaneous measurement of thousands of circulating proteins, greatly enhancing our ability to characterize an individual’s current biological profile^12–15^. Proteomic studies have shown that many proteins serve as sensitive biomarkers of incident cardiometabolic disease, providing information beyond established risk factors and potentially representing more proximal biological subtypes (endotypes) preceding disease onset^13^. Therefore, proteomic changes related to diet may serve as sensitive markers of dietary response and may also reflect the integration of multiple biological inputs into common pathways.

Here, we sought to characterize the proteomic signatures associated with intake of 46 food groups, an a priori diet quality score (APDQS), and two dietary consumption scores (Meat Score and Plant Score) that were previously derived via principal components analysis of food group intake and named based on interpretation of food group loadings, and examine whether proteins associated with each score were associated with current and future risk of CVD in Coronary Artery Risk Development in Young Adults (CARDIA) study. We further validated the associations with incident disease in an independent cohort: the Multi-Ethnic Study of Atherosclerosis (MESA). We hypothesized that proteins linked to dietary scroes reflecting higher intake of plant-based foods, a lower intake of meat, and a higher dietary quality exposures would be associated with a lower risk of CVDand could provide insights into long-term risk for disease development.

## RESULTS

### Characteristics of study participants

This study included 2,347 CARDIA participants for whom the diet history from Year 20 and circulating proteomics from Year 25 were available. This sample had a median age of 51 years, comprised of 57% women and 45% Black participants. Participants were generally overweight (median BMI of 29 kg/m^2^) with a moderate prevalence of diabetes (15%) and had a self-reported median caloric intake of 2,128 kcal/day (25^th^-75^th^ percentile: 1,620 – 2,787 kcal/day). CARDIA study participants were randomly divided into derivation (70%) and validation (30%) samples, balanced on caloric intake (**Table 1, Supplemental Table 1**).

**Table 1.** CARDIA sample characteristics. The CARDIA sample was randomly split into derivation (70%) and validation (30%) samples, balanced by caloric intake. Continuous variables are reported at median (25th, 75th percentile). Categorical variables are reported as n (%). Reported p-values are from two-sided Wilcoxon tests (continuous variables) and two-sided Chi-square tests (categorical variables).

| **Characteristic** | **Overall**<br>N = 2,347 | **Derivation**<br>N = 1,644 | **Validation**<br>N = 703 | **p-value** |
|---|---|---|---|---|
| Age (years) | 51.0 (47.0, 53.0) | 51.0 (47.0, 53.0) | 51.0 (47.0, 54.0) | 0.078 |
| Sex (n) |  |  |  | 0.5 |
| Male | 1,014 (43%) | 702 (43%) | 312 (44%) |  |
| Female | 1,333 (57%) | 942 (57%) | 391 (56%) |  |
| Race (n) |  |  |  | 0.7 |
| Black | 1,043 (44%) | 735 (45%) | 308 (44%) |  |
| White | 1,304 (56%) | 909 (55%) | 395 (56%) |  |
| Body Mass Index (kg/m<sup>2</sup>) | 29 (25, 34) | 29 (25, 33) | 29 (25, 34) | 0.3 |
| Physical Activity Score | 275 (126, 482) | 278 (132, 488) | 268 (117, 472) | 0.4 |
| Caloric Intake (kcal) | 2,128 (1,620, 2,787) | 2,129 (1,620, 2,787) | 2,126 (1,618, 2,787) | 0.6 |
| eGFR (ml/min/1.73 m<sup>2</sup>) | 94 (82, 107) | 94 (82, 107) | 94 (82, 107) | >0.9 |
| APDQS | 62 (53, 71) | 62 (53, 72) | 61 (53, 70) | 0.15 |
| Meat Score | -0.22 (-0.68, 0.47) | -0.22 (-0.68, 0.44) | -0.21 (-0.69, 0.51) | 0.9 |
| Plant Score | -0.18 (-0.66, 0.43) | -0.16 (-0.65, 0.46) | -0.22 (-0.71, 0.36) | 0.052 |
| Diabetes Mellitus at Year 25 (n) | 346 (15%) | 253 (15%) | 93 (13%) | 0.2 |
| CVD at Year 25 (n) | 62 (2.6%) | 39 (2.4%) | 23 (3.3%) | 0.2 |
| Systolic Blood Pressure (mmHg) | 117 (108, 127) | 116 (108, 127) | 117 (108, 126) | >0.9 |
| Diastolic Blood Pressure (mmHg) | 73 (66, 80) | 73 (66, 81) | 73 (66, 80) | 0.7 |
| Total Cholesterol (mg/dl) | 189 (166, 215) | 190 (166, 216) | 188 (166, 211) | 0.8 |
| High-density Lipoprotein (mg/dl) | 55 (45, 67) | 55 (45, 67) | 55 (45, 67) | >0.9 |
| Hemoglobin A1c (%) | 5.50 (5.30, 5.80) | 5.50 (5.30, 5.80) | 5.50 (5.30, 5.80) | 0.4 |
| LV Internal Diastolic Diameter (cm) | 5.13 (4.76, 5.50) | 5.13 (4.74, 5.50) | 5.15 (4.82, 5.52) | 0.2 |
| LV Internal Systolic Diameter (cm) | 3.06 (2.74, 3.40) | 3.04 (2.74, 3.41) | 3.09 (2.75, 3.38) | 0.3 |
| Left Atrium Area (cm<sup>2</sup>) | 16.7 (14.4, 19.3) | 16.6 (14.4, 19.2) | 16.8 (14.5, 19.3) | 0.6 |
| Left Atrium Volume (ml) | 48 (38, 59) | 48 (38, 59) | 48 (39, 60) | 0.5 |
| Four-Chamber Peak Longitudinal Strain (%) | -15.11 (-16.72, -13.55) | -15.07 (-16.69, -13.58) | -15.23 (-16.81, -13.40) | 0.4 |
| 2D LV Mass Indexed to Height | 32 (28, 38) | 32 (28, 38) | 33 (28, 38) | 0.4 |
| Relative Wall Thickness | 0.34 (0.30, 0.39) | 0.34 (0.30, 0.39) | 0.34 (0.29, 0.39) | 0.3 |
| Coronary Artery Calcium Score | 0.00 (0.00, 2.50) | 0.00 (0.00, 2.72) | 0.00 (0.00, 2.04) | 0.2 |
| Abdominal Aortic Calcium Score | 1.2 (0.0, 6.5) | 1.2 (0.0, 6.5) | 1.4 (0.0, 6.5) | 0.9 |
| Coronary Artery Calcium Presence | 673 (29%) | 485 (30%) | 188 (27%) | 0.2 |
| Abdominal Aortic Calcium Presence | 1,197 (52%) | 831 (52%) | 366 (53%) | 0.5 |
| Visceral Fat Volume (cm<sup>3</sup>) | 120 (77, 171) | 119 (78, 170) | 121 (76, 174) | 0.9 |
| Subcutaneous Fat Volume (cm<sup>3</sup>) | 302 (208, 437) | 302 (206, 435) | 303 (216, 445) | 0.3 |
| Liver Attenuation (HU) | 58 (51, 62) | 58 (51, 62) | 58 (51, 63) | 0.3 |
| Pooled Cohort Equations Score | 0.03 (0.01, 0.05) | 0.03 (0.01, 0.05) | 0.03 (0.01, 0.05) | 0.9 |
| Sum of Life Simple 7 Behaviors | 9.00 (7.00, 10.00) | 9.00 (7.00, 10.00) | 9.00 (7.00, 10.00) | 0.7 |

In contrast, participants from MESA Exam 1(N=5,201; **Table 2**) were older (median age 62 years; 25^th^-75^th^ percentile: 53-70 years) and inclusive of participants who self-reported as non-Hispanic White (41%), Black (25%), Hispanic (23%) and Chinese American (11%). MESA participants had a similar BMI (median BMI 28 kg/m^2^) with a moderate prevalence of diabetes (12%).

**Table 2.** MESA Sample Characteristics. Continuous variables are reported at median (25th, 75th percentile). Categorical variables are reported as n (%).

| **Characteristic** | **N=5,201** |
|---|---|
| Age (years) | 62 (53, 70) |
| Female | 2,745 (53%) |
| Race/Ethnicity |  |
| Non-Hispanic White | 2,133 (41%) |
| Chinese American | 588 (11%) |
| Black/African-American | 1,277 (25%) |
| Hispanic | 1,203 (23%) |
| BMI (kg/m<sup>2</sup>) | 27.5 (24.6, 31.1) |
| Physical activity (MET-min/week) | 4,005 (1,995, 7,560) |
| Caloric intake (kcals/day) | 1,540 (1,139, 2,085) |
| eGFR (ml/min/1.73 m<sup>2</sup>) | 79 (69, 92) |
| Systolic blood pressure (mmHg) | 123 (111, 140) |
| High-density lipoprotein (mg/dL) | 48 (40, 59) |
| Lifetime smoking pack years | 0 (0, 15) |
| Diabetes |  |
| Normoglycemia | 4,551 (88%) |
| Diabetes (treated/untreated) | 645 (12%) |
| Anti-hypertensive medication | 1,928 (37%) |
| Lipid lowering medication | 851 (16%) |

### Cross-sectional relations between diet and the circulating proteome

Dietary data in CARDIA is built upon a 100-category questionnaire covering thousands of individual food and beverage products and is summarized into 46 food groups (see **Methods**). Recognizing the complexity and heterogeneity across participants’ dietary patterns (**Figure 1**), we employed linear and logistic regression models of individual proteins for all 46 individual food groups collected by questionnaire and three summative measures of dietary pattern (a prior diet quality score [APDQS], Meat Score, Plant Score – see **Methods**). For individual food group models, we identified 1,110 unique Soma aptamers associated with ≥1 food group in CARDIA at an FDR of 5% (in both derivation and validation samples) in models adjusted for age, sex, race, BMI, caloric intake, physical activity, and eGFR (**Figure 2A, Supplemental Table 2)**. Four food groups accounted for the bulk of proteomic associations: regular red meat (N=260 aptamers), green vegetables (N=612 aptamers), fruit (N=624 aptamers), and whole grains (N=55 aptamers). In models of summative dietary exposure, we identified 1,317 aptamers associated with APDQS, 125 aptamers associated with the Meat score, and 1,355 aptamers associated with the Plant score. In broad terms, we observed a pattern where proteins *positively* associated with a “healthy” food group/pattern (e.g., vegetables, whole grains) were, in general, correspondingly *negatively* associated with an “unhealthy” food group/pattern (e.g., red meat, soft drinks).

**Figure 1.**
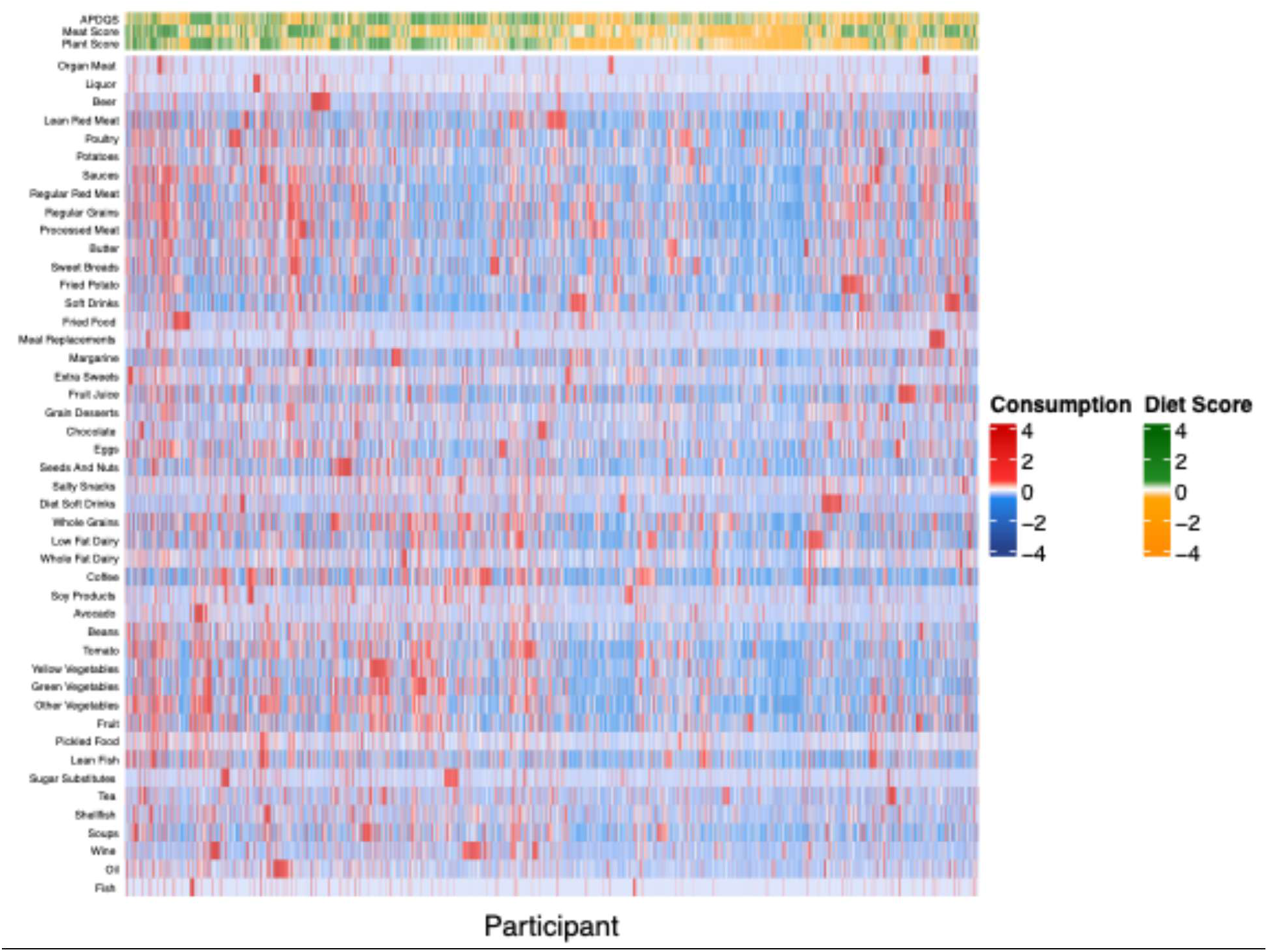
Dietary Patterns of CARDIA Participants. Heatmap displaying consumption of each food group (row) by each participant (column). Annotation bars plot each participant’s questionnaire-based a priori diet quality score (APDQS), Meat and Plant Scores. Values were mean-centered and standardized to unit variance for each food group and dietary pattern score.

**Figure 2.**
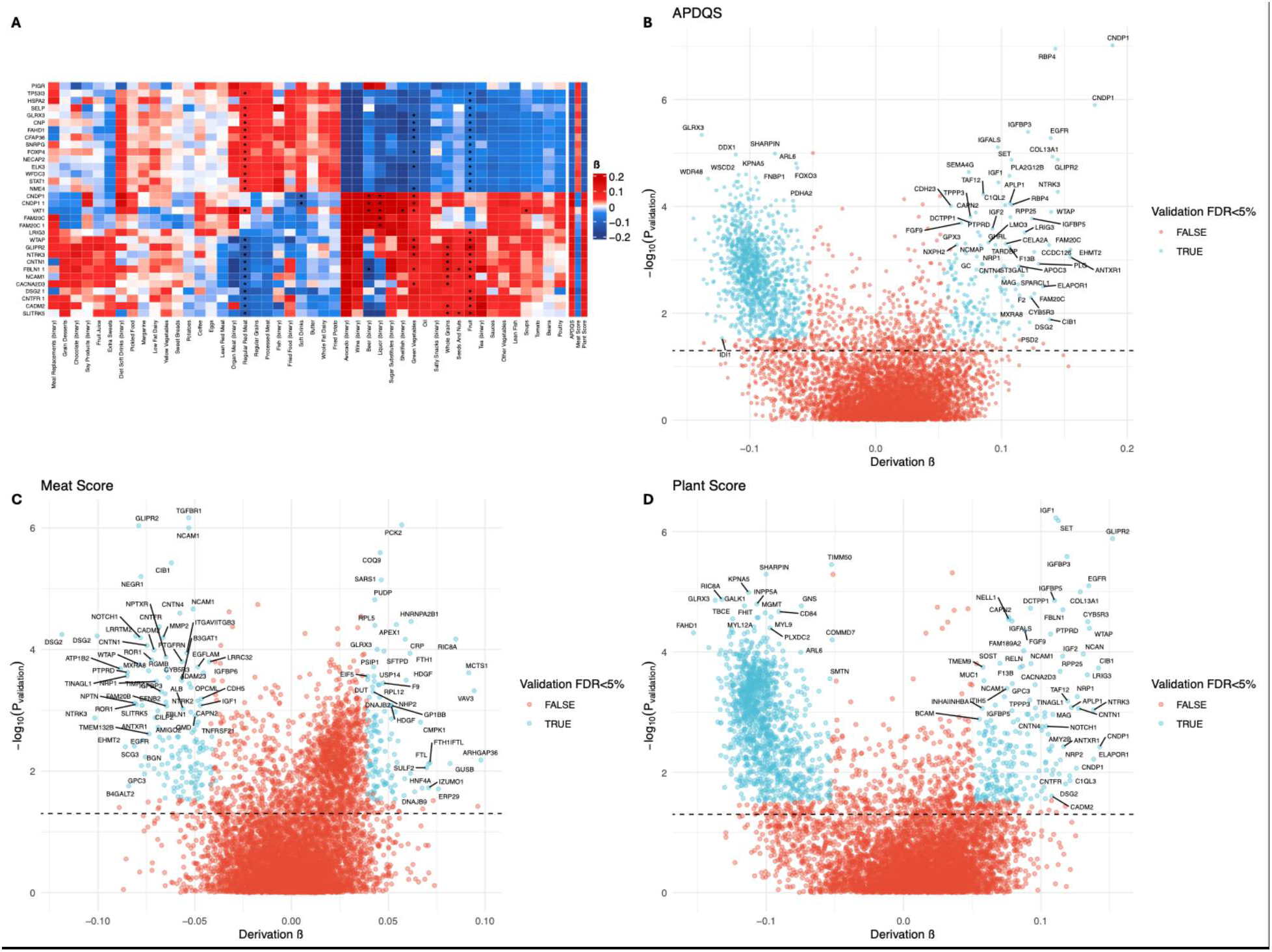
Proteomic architecture of dietary pattern. (A) Beta coefficients for the associations of individual proteins to food groups and diet quality scores in the derivation sample. Associations with FDR < 0.05 in both the derivation and validation set are marked. Proteins with >8 food group associations with FDR < 0.05 in the derivation sample are shown. The color scale shown represents both the heatmap and the annotation columns. (B, C, D) Volcano plots of associations between each diet scores and individual protein from the derivation sample against –log_10_(p-value) of each association in the validation sample. Displayed regressions were adjusted for age, sex, race, BMI, physical activity, caloric intake, and eGFR. APDQS = a priori diet quality score; eGFR = estimated glomerular filtration rate.

Examining the proteins identified across multiple food groups, several molecular pathways are represented: metabolism (GUSB^16^, FAHD1^17^, GAPDH^18^, CYB5R3^19^, PEPCK-M^20^), cell-cycle regulation (FOXM1^21^, PIN1^22^, RIC8A^23^, SARS1^24^), RNA metabolism (HNRNPA1^25^, RPP25^26^), extracellular matrix (TINAGL1^27^, FBLN1^28^), and angiogenesis (ELK3^29^) among others. Using the REACTOME database for pathway analysis, we observed a greater degree of pathway enrichment for proteins associated with APDQS or Plant score, compared to those associated with the Meat score. Proteins *positively* associated with the APDQS and Plant score identified pathways of insulin-like growth factor regulation and uptake by insulin-like growth factor binding proteins^30^, glycosaminoglycan metabolism^31^; whereas proteins *negatively* associated with APDQS and Plant score identified platelet activation and VEGFA-VEGFR2 pathway, among others. In contrast, proteins *positively* associated with the Meat score did not identify any enriched pathways; proteins *negatively* associated with the Meat score identified pathways related to APDQS and Plant score, including glycosaminoglycan metabolism (**Figure 3**, **Supplemental Table 3**).

**Figure 3:**
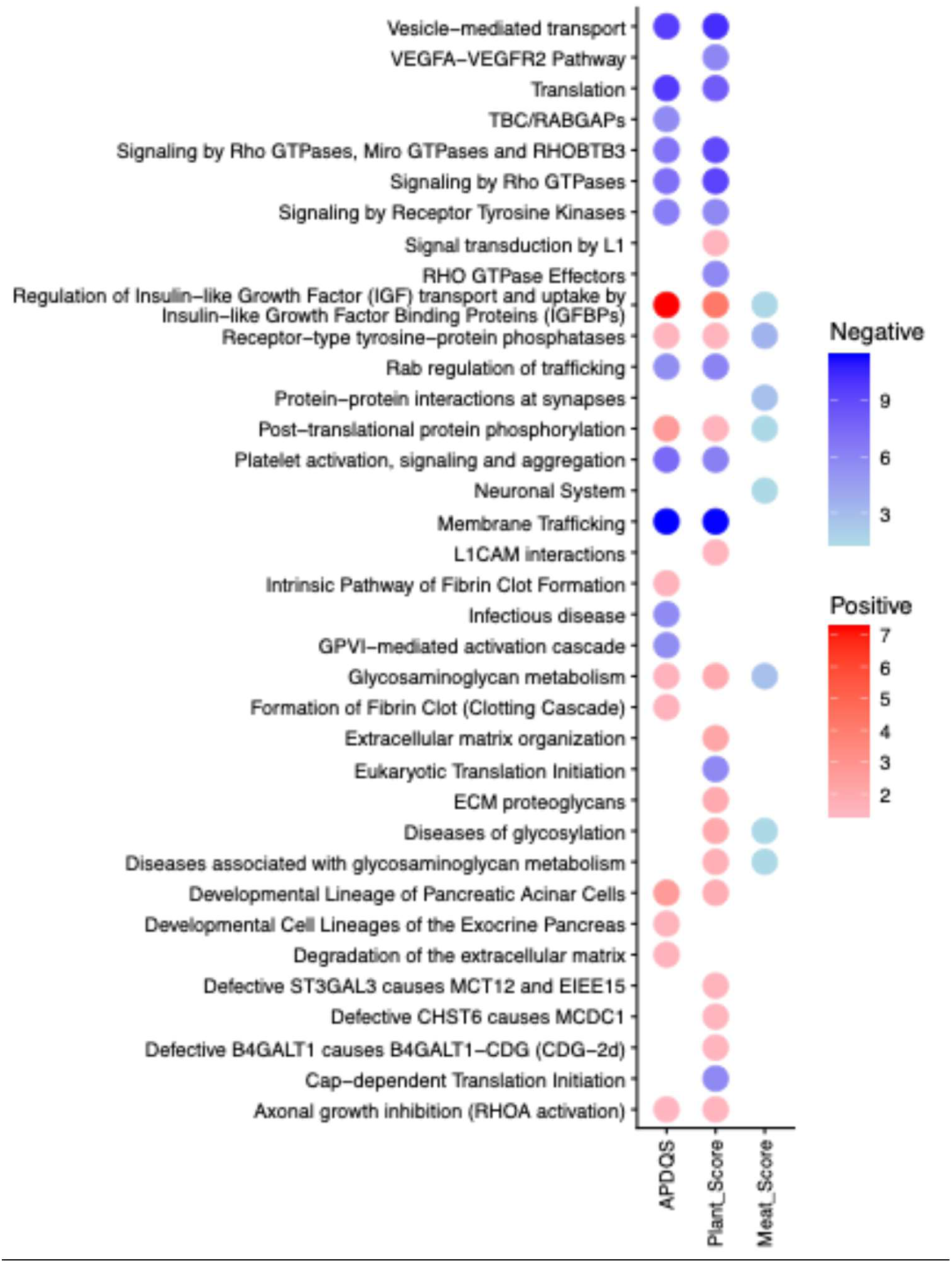
REACTOME Pathway analysis of proteins linked to dietary patterns. Proteins related to dietary patterns (APDQS, Meat Score, Plant Score) with an FDR<5% across both derivation and validation samples, were analyzed for pathway enrichment using the REACTOME database. Pathway analysis for each diet pattern was split into sets of proteins positively or negatively associated with the pattern. Color scale refers to the -log_10_(p-value).

### Multi-protein signatures capture dietary exposure and are associated with cardiovascular risk

To develop parsimonious multi-protein scores reflective of dietary exposure, we employed least absolute shrinkage and selection operator (LASSO) regression models for each of the summative measures of diet (APDQS, Meat score, Plant score). From 7,228 aptamers, LASSO selected 98 aptamers for APDQS, 33 aptamers for the Meat score, and 44 aptamers for the Plant score (**Figure 4A, Supplemental Table 4)** and demonstrated good calibration with the parent diet scores (Pearson R ≈ 0.33-0.56; **Figures 4B, 4C**). Sex and race were the primary explanatory terms for variance in the multi-protein scores: Black participants had lower multi-protein scores of plant consumption, men had higher multi-protein scores of meat consumption, and White participants had higher multi-protein scores of APDQS, on average (**Supplemental Figure 1**). Multi-protein scores of diet were associated with traditional cardiovascular risk factors and phenotypes of subclinical cardiovascular disease in patterns similar to their respective parent dietary measures. Specifically, the multi-protein score of meat consumption was associated with an adverse cardiovascular risk profile (e.g., greater coronary artery calcium, visceral fat, hemoglobin A1c, among others), whereas the multi-protein scores of APDQS and plant consumption were associated with a more beneficial cardiovascular risk profile (**Figure 5, Supplemental Table 5)**.

**Figure 4.**
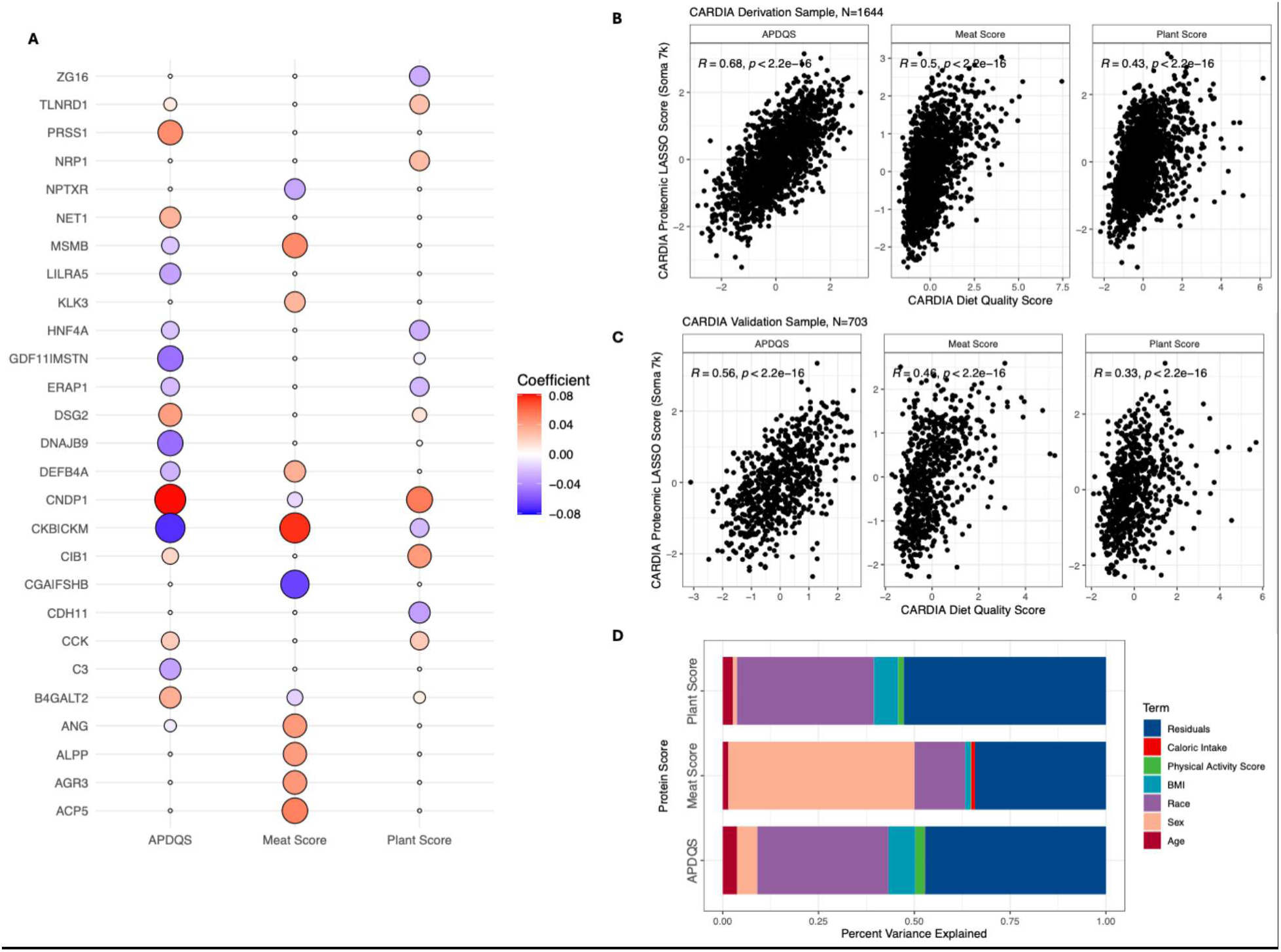
Multi-protein scores of dietary patterns. (A) Balloon plot of coefficients of proteins retained in each LASSO-derived proteomic score. Proteins with the 10 highest magnitude coefficients for each proteomic score are shown. (B, C) Calculated values of each protein score for each CARDIA participant in the derivation and validation samples plotted against their respective parent diet quality scores. (D) Proportion of variance within each proteomic score explained by covariates included in other models (age, sex, race, BMI, physical activity, and caloric intake). APDQS = a priori diet quality score.

**Figure 5.**
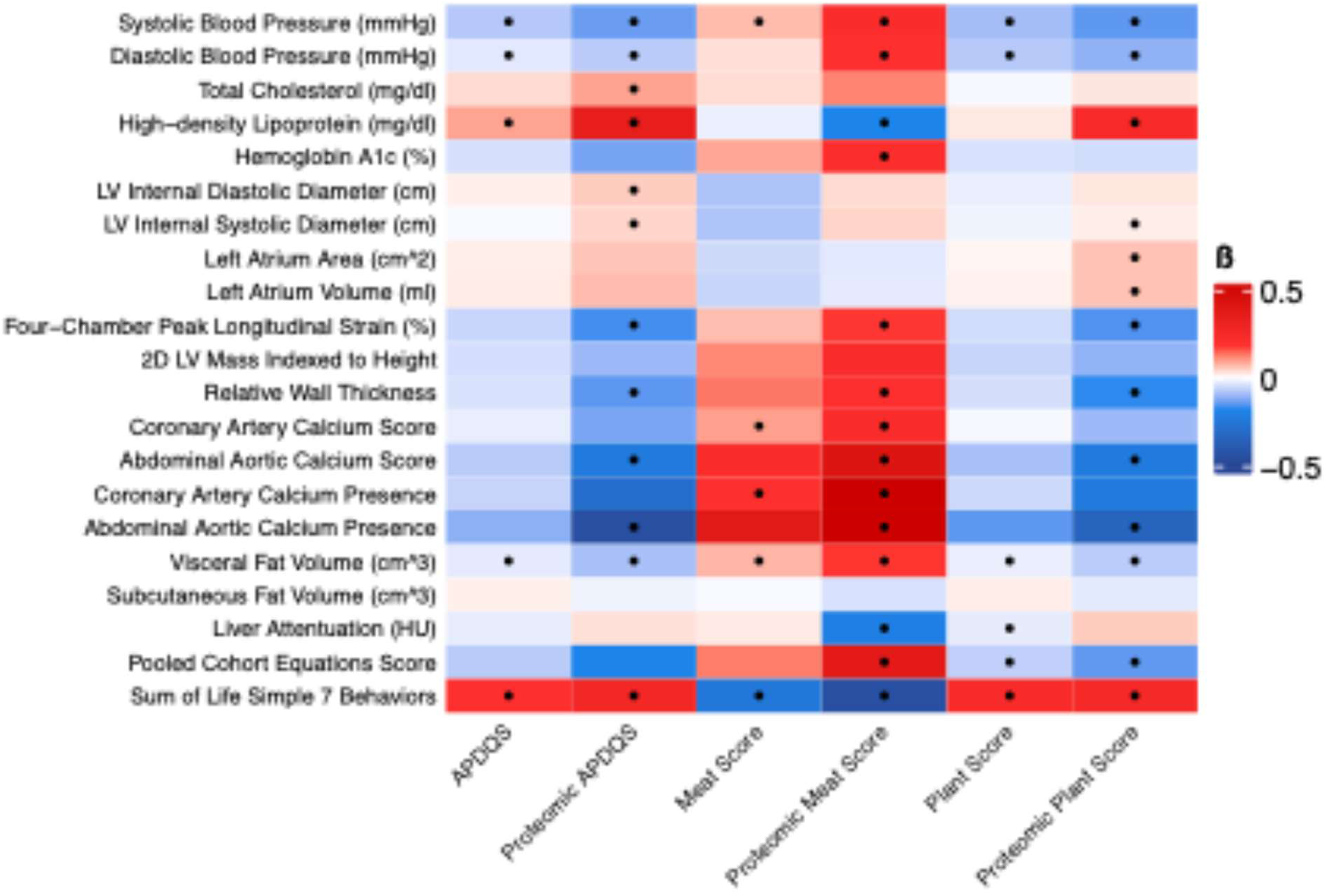
Proteomic signatures of dietary patterns identify subclinical cardiometabolic disease. Associations between clinical variables and each parent and proteomic score in the derivation sample, controlled for age, sex, race, physical activity, caloric intake and eGFR. Associations with FDR < 0.05 in both the derivation and validation set are marked. APDQS = a priori diet quality score; LV = left ventricular; eGFR = estimated glomerular filtration rate.

Recognizing the differential patterns of association with cardiovascular risk factors between the various multi-protein scores, we explored the association of each multi-protein score with incident CVD and death in CARDIA. Over a median of 10 years, there were 80 cases of CVD and 97 deaths. Both APDQS and plant consumption measures (i.e., the phenotype and the protein score) showed a trend toward decreased risk for CVD (HR per 1 SD higher APDQS protein score in CARDIA derivation sample: 0.77, P=0.19; plant protein score HR: 0.81, P=0.27) and death (HR per 1 SD higher APDQS protein score in CARDIA derivation sample: 0.56, P=0.001; plant protein score HR: 0.56, P=0.0006) in both CARDIA derivation and validation samples whereas measures of meat consumption showed a trend toward increased risk for CVD (HR per 1 SD higher meat protein score in CARDIA derivation sample: 1.42, P=0.16) and death (HR per 1 SD higher meat protein score in CARDIA derivation sample: 1.32, P=0.18; **Figure 6, Supplemental Table 6**). However, the limited number of events reduced statistical power in CARDIA and models did not consistently meet statistical significance across both derivation and validation samples. Accordingly, we re-calibrated the SomaScan derived multi-protein scores for use in MESA which employed the Olink Explore 3072 platform (see **Methods**) with the recalibrated scores showing excellent fit with the original versions (R=0.94-0.99, **Supplemental Figure 2, Supplemental Table 7**).

**Figure 6.**
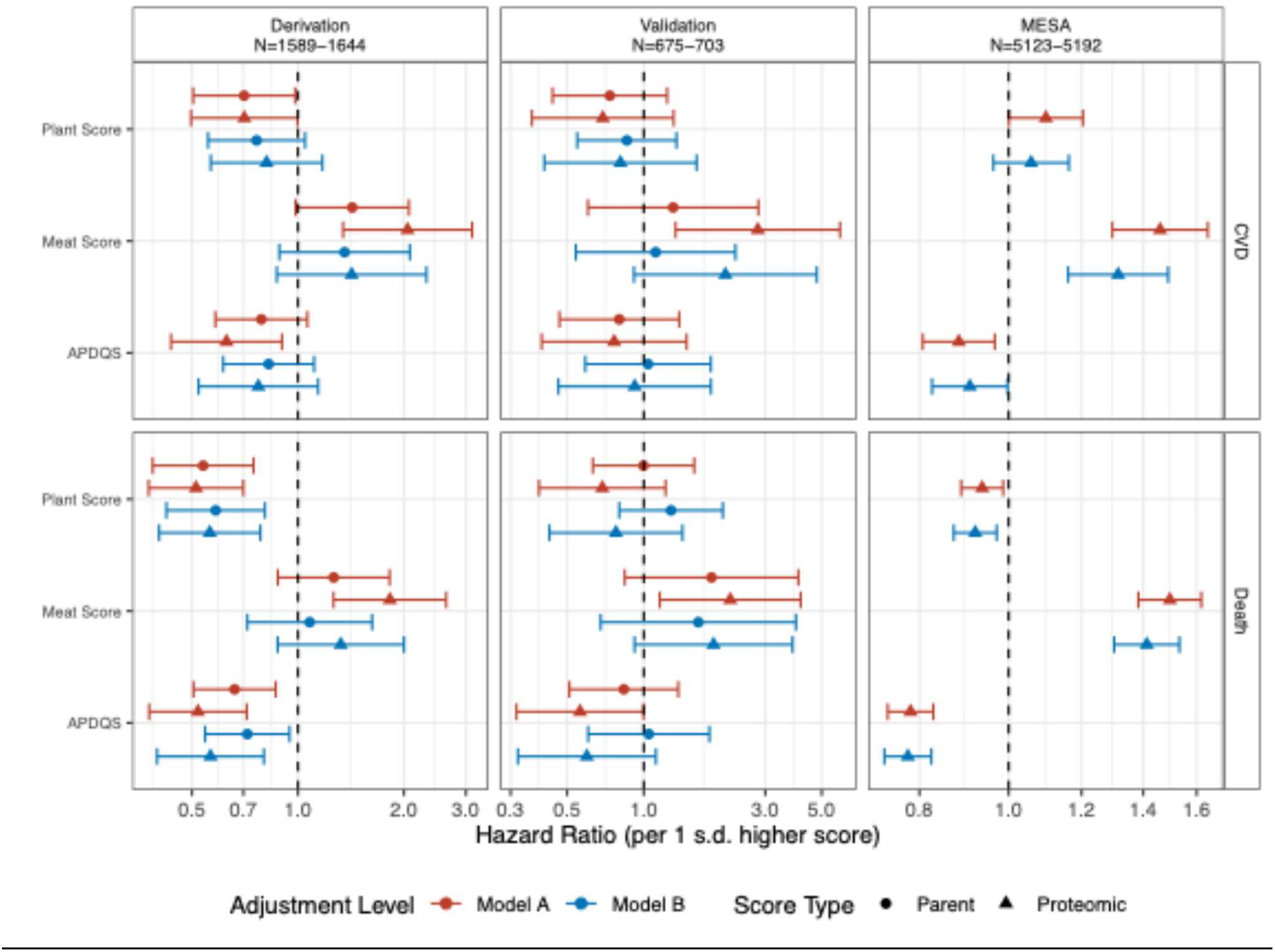
Proteomic signatures of diet are associated with risk of CVD and death. Cox models for fatal or non-fatal CVD and death as a function of each parent and proteomic score. Model A was adjusted by age, sex, race, BMI, physical activity, caloric intake, and eGFR. Model B was further adjusted for lifetime pack-years smoked, high density lipoprotein, total cholesterol, systolic blood pressure, visceral fat volume (in CARDIA only), diabetes, use of anti-hypertensive medication, and use of cholesterol-lowering medication. Sample size reported as range given participant exclusions for missing co-variate data. APDQS = a prior diet quality score; s.d. = standard deviation.

In MESA, over a median 18.9 years of follow-up, there were 714 cases of CVD and 1,626 deaths. Consistent with the observations in CARDIA, the multi-protein score of meat consumption associated with increased risk of CVD and death (HR per 1 SD higher score: 1.31 [CVD] and 1.41 [death], P<0.001 for both), and the multi-protein score of APDQS associated with decreased risk of CVD and death (HR per 1 SD higher score 0.91 [CVD] and 0.78 [death], P<0.05 for both; **Supplemental Table 6**, robust to adjustment for age, sex, race, caloric intake, smoking status, physical activity, diabetes, blood pressure, and HDL. While the multi-protein score of plant consumption associated with decreased risk of death in MESA (HR per 1 SD higher score, 0.92, P=0.002), it was directionally associated with increased CVD risk albeit without meeting statistical significance (HR per 1 standard deviation higher score, 1.06, P=0.2). The reason for this disparity between CARDIA and MESA is unclear, but may reflect the weak relationship of the multi-protein score of plant consumption with phenotype in CARDIA (**Figures 4B-C**), which is likely driven by the underlying dietary assessment, or unmeasured confounding factors present in MESA.

## DISCUSSION

The relationship between diet and cardiovascular health is well established and improving dietary intake remains a primary public health target for risk reduction^1–3,32^. Although specific dietary interventions differ across studies, a consistent feature of interventions that successfully show a reduction in CVD risk is an emphasis on plant-based consumption (fruits, vegetables, mixed nuts) in contrast to a standard Western diet, which is high in saturated fat and meat. These findings form the foundation of several national-level dietary guidelines^1,33,34^. With the advent of high-throughput molecular profiling (e.g., proteomics, metabolomics), agnostic assessments of the molecular architecture of diet are possible^12–15^. We theorized that use of these tools would facilitate discovery of the biological impact of diet and its role in CVD prevention.

In the current study, we quantified ≈7,000 circulating proteins in over 2,300 participants from the CARDIA study and examined their cross-sectional relations with dietary exposures collected from a 100-category questionnaire covering thousands of food items. This represents one of the largest queries of associations between circulating proteins and dietary intake^13–15^. Proteins associated with dietary exposures generally reflected cellular and tissue-level processes involved in both nutrient processing and utilization. For example, GUSB (genetically associated with cardiometabolic disease^35^), GAPDH (glycolytic enzyme which regulates generation of pathogenic end products^36^), CYB5R3 (appears to play a role in healthy aging^19,37^), PEPCK-M (may be involved in metabolic dysfunction-associated steatotic liver disease [MASLD]^38^) participate in pathways of macronutrient catabolism and gluconeogenesis. In addition, we identified many proteins involved in the cell-cycle regulation, such as FOXM1 and PIN1 (both implicated in MASLD pathogenesis^39,40^), RIC8A^23^, and SARS1^24^, implicating a potential relationship between dietary habits and cellular growth/repair. Our results also provide evidence for tissue-level responses to nutrient availability in the dietary associations of extracellular matrix (ECM) structural proteins - LAMA2 (may be involved in regulation of adipose tissue^41^), BGN (protective of radiation induced injury of cardiomyocytes^42^), TINAGL1 (genetically implicated in hypertension^43^) and FBLN1 (upregulated in myocardial fibrosis^44^) - and proteins involved in ECM remodeling (MMP2, centrally involved in maladaptive responses to hypertension^45^) as well as proteins involved in angiogenesis (ELK3^29^). Many proteins identified have putative or established roles in cardiometabolic disease including hypertension (ACE2^46^, REN^47^, LNPEP^48^), diabetes (PCK2^49^, AMY2A, AMY2B^50^, CMPK1^51^, IGF1^52^), MASLD (FOXM1^39^, PIN1^40^), atherosclerosis (BGN^53^, GPX3^54^, IL1RAP^55^), and heart failure (TIMP2^56^, MMP2^56^, ADAMTS13^57^). Importantly, many associations identified in the CARDIA derivation sample, did not replicate in the CARDIA validation sample, and there was a high attrition with increasing adjustment for cardiovascular risk factors. These challenges with replication may reflect inter-individual differences in food processing, potentially due to differences in the microbiome and digestive enzymes. Overall, these results highlight associations between dietary exposure and several aspects of cellular metabolism, many of which have been implicated in the development of cardiometabolic disease.

We also sought to examine whether the proteins associated with each of three dietary scores were associated with CVD risk. Multi-protein scores for all three dietary patterns, representing meat consumption, plant consumption, and overall diet quality, respectively, were related to cardiovascular risk factors (blood pressure, lipids, visceral fat) and markers of subclinical cardiovascular disease (coronary artery calcium score, left ventricular global longitudinal strain). As expected, multi-protein scores of “beneficial” diet patterns (APDQS, plant consumption) were associated with decreased risk of all-cause mortality, and the multi-protein score for diet quality additionally with a reduced risk of incident CVD in MESA, with directionally similar but non-significant associations seen in CARDIA. The multi-protein score of “adverse” diet pattern (meat consumption) was associated with increased risk of CVD and death in MESA, again with similar associations seen in CARDIA that did not reach significance.

Our findings mirror those in the recent literature. A recent study from the UK Biobank examined associations between ≈3,000 circulating proteins and multiple dietary patterns (DASH, MED, AHEI-2010, among others) in ≈22,000 participants^13^. Similar to our findings, they found that proteomic signatures of dietary patterns were associated with multi-organ morbidity and mortality, and identified several proteins as likely mediators of the diet-disease relationships: FSTL3, STC1, CD302, LEP and FABP4. Additional analyses from the Atherosclerosis Risk in Communities Study (ARIC)^14^ and Framingham Heart Study (FHS)^15^ have described proteomic markers of diet with several targets overlapping in our study: LEP, IGFBP1, GUSB, DUSP13, CDH23, and IL1RN, among others. Consistent with these studies (UK Biobank, ARIC, FHS), we observed a protective association with multi-protein scores of plant consumption and APDQS on CVD and mortality^13–15^.

Our study presents the largest proteomic profiling of diet (N≈7,000 proteins) within a deeply phenotyped longitudinal cohort study (CARDIA) enabling comprehensive cross-examination of diet, circulating proteins, cardiovascular risk factors, subclinical CVD, and incident disease. There are several caveats to bear in mind with the interpretation of these results. As stated earlier, the dietary assessment is specific to CARDIA, but is one of most detailed assessments conducted at epidemiological scale. Reassuringly, the relationship of proteomic markers of dietary patterns to clinical outcomes replicated in MESA which reinforces the generalizability of our findings. The model fits for the multi-protein scores of diet are modest (rho≈0.5), suggesting these are imperfect tools to capture dietary exposure. However, this level of performance is in line with other published proteomic and metabolomic models of diet^12,13^, and may reflect inter-individual differences in food processing. While there may be concerns about the cross-platform translation (SomaLogic in CARDIA to Olink in MESA), the replication of results suggests that the concerns are at least partially alleviated with multi-protein scores^58^.

In summary, this study defined the circulating proteomic architecture of diet using approximately 7,000 circulating proteins and 46 food groups. Proteomic instruments of dietary pattern (1) captured dietary exposures, (2) were related to cardiovascular risk factors and markers of subclinical CVD, and (3) were associated with incident CVD and death across two cohorts. These findings suggest that circulating proteins may serve as surrogate measures of dietary exposure and warrant further evaluation of proteomic signatures of diet in personalized CVD risk assessment. Future studies assessing changes in these proteomic signatures in response to dietary interventions would further clarify their clinical utility for monitoring adherence to dietary prescriptions.

## METHODS

Data for this study were obtained from two NIH-funded, longitudinal cohort studies focused on cardiovascular disease. Detailed reports of study recruitment, clinical assessment, and proteomic quantification have been published previously; key aspects relevant to this analysis are summarized here, with attribution to these prior publications given by this statement^59–69^.

## Data availability

Data for this study is available through the coordinating centers for CARDIA (https://www.cardia.dopm.uab.edu) and MESA (https://mesa-nhlbi.org).

## Code availability

Code for this study is available at https://github.com/asperry125/Proteomics-of-diet.

## Study cohorts

### Coronary Artery Risk Development in Young Adults (CARDIA)

CARDIA is a population-based, longitudinal prospective cohort study with aims to investigate the development of CVD risk factors from young adulthood to midlife^59^. The study enrolled 5,115 participants at four field centers (Birmingham, AL; Chicago, IL; Minneapolis, MN; and Oakland, CA) in 1985-86, balancing recruitment by sex, age, race, and education level. Participants were contacted annually and serial in-person examinations were performed at 2-5 year intervals. For this study, we included 2,347 participants for whom diet histories from the Year 20 examination (2005-06) and circulating proteomics from the Year 25 examination (2010-11) were available. We included demographic and lifestyle variables (Year 25), measures for standard clinical and biochemical CVD risk factors (Year 25), imaging indices for CVD risk (Year 25), and clinical outcomes data (follow-up beginning at Year 25) in our analysis. Participants with extreme values for caloric intake (<600 or >6000 for females, <800 or >8000 for males) were excluded from our analysis. Participants with prevalent CVD (defined below, see “Clinical Assessment”) at Year 25 were excluded from survival analysis for incident CVD.

### Multi-Ethnic Study of Atherosclerosis (MESA)

MESA is a population-based, longitudinal prospective cohort study designed to investigate subclinical CVD and risk factors for progression^62^. The study enrolled 6,814 participants without clinical evidence of CVD at six field centers (Wake Forest University, Columbia University, Johns Hopkins University, University of Minnesota, Northwestern University, and University of California - Los Angeles) in 2000-02. We included 5,201 participants for whom circulating proteomics from Exam 1 (2000-2002) and outcomes data were available. After baseline, yearly adjudication of incident events was conducted, with data included from the most recent follow-up (2020).

### Dietary assessment in CARDIA

One-month diet history was assessed at Year 20 via interviews in which participants reported the quantity and frequency of consumption of food and beverages in 100 categories covering 1,609 individual food and beverage products^60^. Trained interviewers began with broad questions about categories and narrowed down to specific foods to assess quantity and frequency of consumption. For example, a positive response to “Do you eat meat?” would have been followed by open-ended questions regarding consumption of each specific type of meat mentioned by the participant. These data were converted to servings per day values for 158 diet categories previously defined by the University of Minnesota Nutrition Coordinating Center^70^ by summing consumption of foods and beverages in each category.

Beyond quantifying consumption of individual food groups, we studied 3 summative measures of dietary pattern: the a priori diet quality score (APDQS), and principal components based measures of meat and plant consumption. The APDQS score was designed by Meyer et. al. and calculated for Year 20 as follows (attribution to prior publications reporting these methods is given by this statement)^63,64^. One hundred fifty-eight diet categories derived from the CARDIA dietary assessment were collapsed into 46 food groups. Investigators classified all 46 food groups as beneficial (n=20), adverse (n=13), or neutral (n=13), based on their hypothesized effects on health and results of previous studies. Participants’ consumption in each of the non-neutral groups was sorted into quintiles that were scored 0 to 4 if beneficial and 4 to 0 if adverse. Food groups with a large proportion of non-consumers were scored as 0 for non-consumers and 1-4 for consumers if beneficial and 4 for non-consumers and 0-3 for consumers if adverse. Quintile scores for all categories were summed for each participant to obtain their APDQS value, which has a theoretical maximum of 132. Meyer et al. derived two dietary pattern scores by performing principal component analysis (PCA) with varimax rotation on consumption values for the 46 food groups and extracting the two most explanatory components^64^. These components were labeled as a “meat” dietary pattern and a “fruit-vegetable” dietary pattern based on examination of their food group factor loadings. These dietary pattern scores were calculated for each participant by multiplying each food group coefficient with consumption in each group and summing across all food groups. We obtained diet pattern scores derived from PCA with varimax rotation of Year 20 data for our analysis.

For use in statistical modeling, consumption for food groups for which >1/3 of participants were non-consumers were coded as 0 for non-consumers and 1 for consumers. Rank-based inverse normal transformation was applied to all continuous food groups. The APDQS, meat consumption, and plant consumption scores were mean-centered and standardized to unit variance prior to all regressions.

### Quantification of the circulating proteome

Proteomic quantification in CARDIA was performed using the SomaScan 7k Assay, an aptamer-based platform, on peripheral blood samples. Methods describing the handling of proteomics data in CARDIA has been previously published, with attribution given by this statement^71^. A total of 7,524 circulating aptamers (6,405 unique proteins by UniProt identifier) were quantified. Sixty-eight participants had >1 measurement of plasma proteins (at the same visit), and their protein data was averaged. We excluded non-human aptamers (N=233) and aptamers with a coefficient of variation >20% (N=61). No outliers were identified using a principal components based examination of the proteome. CARDIA SomaScan protein levels were log_2_ transformed, mean-centered, and standardized to unit variance prior to all regressions. Proteomic quantification in MESA was done with the Olink Explore 3072 panel (Olink Proteomics AB, Uppsala, Sweden). For each target protein, Olink employs paired oligonucleotide-conjugated antibodies for hybridization, that are extended using DNA polymerase, generating a unique signal that enables identification and quantification of the target protein. Relative protein abundance is reported via Olink’s proprietary unit: Normalized Protein eXpression (NPX), with NPX values mean-centered, and standardized to unit variance prior to inclusion in a multi-protein score.

## Clinical assessment

### CARDIA

Age, sex, race, and lifetime pack-years of smoking were determined via self-report. Physical activity (PA) was assessed through an interviewer-administered CARDIA Physical Activity History questionnaire, which is a simplified form of the Minnesota Leisure Time Physical Activity Questionnaire^65^. A PA score was calculated as the product of the frequency and intensity of each activity, summed across all activities^61^. A set of 3 blood pressure measurements was obtained by staff and the mean systolic and diastolic blood pressure (SBP and DBP, respectively) were calculated for each participant. Serum creatinine, total cholesterol (TC), high-density lipoprotein (HDL), and hemoglobin A1c (HbA1c) levels were measured on peripheral, venous blood samples. Estimated glomerular filtration rate (eGFR) was calculated by the MDRD equation^15^.

Transthoracic echocardiography was performed using standardized protocols across all centers followed by offline interpretation^66^. Heart chamber dimensions were obtained from M-mode measurements. The Devereux formula was used to calculate left ventricle (LV) mass, which was subsequently indexed to height. Four-chamber longitudinal strain values were obtained from speckle-tracking images obtained from multiple views for three cardiac cycles.

Visceral and subcutaneous fat volumes were calculated using a 10 mm computed tomography (CT) slice of abdomen centered at the L4-L5 disk space^67^. Liver attenuation was calculated as the mean attenuation on CT across 9 liver subregions^68^. Coronary artery calcium (CAC) and abdominal aortic calcium (AAC) were coded as log_2_(x+1) transformations of the respective raw total calcium values on CT to mitigate the right-skewness^69^. Diabetes mellitus was coded as present if a participant reported using medication for diabetes, had a fasting plasma glucose ≥ 126 mg/dl, had a 2-hour glucose ≥ 200 mg/dl after an oral glucose tolerance test, or had a hemoglobin A1c ≥ 6.5%.

Cardiovascular disease (CVD) was defined as myocardial infarction (MI), non-MI acute coronary syndrome, heart failure, stroke, carotid artery disease, peripheral artery disease (PAD), atherosclerotic coronary heart disease, other atherosclerotic disease (e.g. abdominal aortic aneurysm, complications of PAD), and non-atherosclerotic cardiac disease (e.g. non-ischemic cardiomyopathy). Participants were contacted annually to inquire about interim CVD events, and for each event, medical records were obtained and adjudicated by 2 morbidity and mortality committee members. Survival models began with time = 0 at the Year 25 exam date (the date of proteomics samples). Participants with CVD at Year 25 were excluded from survival analyses for incident CVD.

### MESA

Age, sex, race, and smoking status were determined via self-report at the baseline in-person exam. Participants were asked to bring the bottles for all medications they had taken in the past two weeks to the baseline exam, which were categorized by study staff. (i..e, antihyperglycemic, antihypertensive, or for lipid-lowering purposes). The MESA Typical Week Physical Activity Survey (TWPAS), developed from the Cross-Cultural Activity Participation Study^72^, was a 28-item questionnaire used to assess participation in various physical activities during the past month and informed our calculation of PA as “average daily time spent in moderate to physical PA.” Seated blood pressure, and height and weight were taken in duplicate by trained study staff, with the latter used to calculate BMI in kg/m^2^. A fasted blood draw was used to assess HDL-C, total cholesterol, and fasting glucose (for diabetes status). The presence of diabetes was established via fasting gluxose ≥126 mg/dL, a self-reported diagnosis of type 2 diabetes, or taking diabetes medications.

At intervals of 9–12 months participants were contacted via telephone to ascertain about interim hospital admissions, and CVD outpatient diagnoses, validated via medical records abstracted by trained medical personnel (inpatient diagnosis) or next-of-kin interviews (out-of-hospital events). Next-of-kin interviews established deaths, validated by death certificates. MESA validated 98% of reported hospitalized cardiovascular events in this way, and 95% of reported outpatient diagnoses. Incident CVD, defined as MI, fatal or non-fatal strokes (not transient ischemic attack), resuscitated cardiac arrest, and fatal CHD, were independently classified by two physicians.

## Statistical methods

### Cross-sectional relations of dietary patterns and circulating proteins

We applied linear and logistic regression models to summative measures of diet (e.g., APDQS, Meat consumption, Plant consumption) and individual food groups quantified in the CARDIA dietary assessment (see “Dietary assessment in CARDIA” above) as a function of individual protein levels (independent variable) with adjustments for age, sex, race, BMI, physical activity, caloric intake, and eGFR. To control for type 1 error, we employed a Benjamini-Hochberg false discovery rate (FDR) of <5%.

### Deriving a multi-protein score of diet

Considering the large number of proteins quantified, we chose least absolute shrinkage and selection operator (LASSO) to define parsimonious multi-protein scores of diet. For each of the summative measures of dietary pattern (APDQS, Meat consumption, Plant consumption), LASSO models were built using 7,228 SomaScan aptamers as predictors with cross-validation for hyperparameter optimization. To quantify the contribution of clinical characteristics (age, sex, race, BMI, caloric intake, physical activity) on the multi-protein scores, we used type 1 (sequential) analysis of variance (ANOVA). Multi-protein scores were examined for their relationship with traditional cardiovascular risk factors and measures of subclinical cardiovascular disease in linear and logistic regression models, adjusted for age, sex, race, physical activity, caloric intake, and eGFR. For translation of these multi-protein scores into MESA (which employed Olink Explore 3027 proteomics), we recalibrated the LASSO model using only the subset of proteins common to both the SomaScan 7k and Olink Explore 3027 platforms, as defined by UniProt identifier, a technique our lab has used before^71^.

### Association of multi-protein scores with incident CVD and death

Using time to event data in CARDIA and MESA, we examined the relations of the multi-protein scores with incident CVD and all-cause death in both cohorts. Multi-protein scores were mean-centered and standardized to unit variance in both cohorts. Prevalent cases of CVD were removed for models of incident CVD. CVD event adjudication is defined above (see “Clinical assessment”). Non-events were censored at the last known time alive. Models were adjusted for age, sex, race, smoking status in pack-years, caloric intake, physical activity, eGFR, diabetes, BMI, systolic blood pressure, use of anti-hypertensive medication, use of lipid lowering medication, total cholesterol and HDL. Models in CARDIA were additionally adjusted for visceral fat volume, which was not available in MESA.

## Acknowledgements

The Coronary Artery Risk Development in Young Adults Study (CARDIA) is conducted and supported by the National Heart, Lung, and Blood Institute (NHLBI) in collaboration with the University of Alabama at Birmingham (75N92023D00002 & 75N92023D00005), Northwestern University (75N92023D00004), University of Minnesota (75N92023D00006), and Kaiser Foundation Research Institute (75N92023D00003). This manuscript has been reviewed by CARDIA for scientific content.

The MESA is conducted and supported by the National Heart, Lung, and Blood Institute (NHLBI) in collaboration with MESA investigators. Support for MESA is provided by contracts 75N92025D00022, 75N92020D00001, HHSN268201500003I, N01-HC-95159, 75N92025D00026, 75N92020D00005, N01-HC-95160, 75N92020D00002, N01-HC-95161, 75N92025D00024, 75N92020D00003, N01-HC-95162, 75N92025D00027, 75N92020D00006, N01-HC-95163, 75N92025D00025, 75N92020D00004, N01-HC-95164, 75N92025D00028, 75N92020D00007, N01-HC-95165, N01-HC-95166, N01-HC-95167, N01-HC-95168, N01-HC-95169, UL1-TR-000040, UL1-TR-001079, UL1-TR-001420, UL1TR001881, and R01HL105756. The authors thank the MESA participants and the MESA investigators and staff for their valuable contributions. A full list of participating MESA investigators and institutions can be found at http://www.mesa-nhlbi.org. Molecular data for the Trans-Omics in Precision Medicine (TOPMed) program was supported by the NHLBI. Proteomics for “NHLBI TOPMed: Whole Genome Sequencing and Related Phenotypes in the Multi-Ethnic Study of Atherosclerosis” (phs001416) was performed at Beth Israel (HHSN268201600038I). Core support including phenotype harmonization, data management, sample-identity QC, and general program coordination were provided by the TOPMed Data Coordinating Center (R01HL-120393; U01HL-120393; contract HHSN268201800001I). We gratefully acknowledge the studies and participants who provided biological samples and data for TOPMed.

